# Shared Decision-Making to Improve Cardiovascular Preventive Care: Results of a Stepped-Wedge, Cluster-Randomized Pragmatic Trial

**DOI:** 10.64898/2026.12.16.26370705

**Authors:** Megan E. Branda, Victor Montori, Vivek Nautiyal, Charanjit S. Khurana, Yvonne L. Gomez, Hugh Jackson, Ashlee Dagoberg, Kelly Louks, Derek L. Gravholt, Misk A. Al Zahidy, Randal J. Thomas, Victor M. Montori, Jennifer L. Ridgeway

**Author notes:** Corresponding author: Megan E. Branda, MS, Knowledge and Evaluation Research Unit, Department of Medicine, Division of Clinical Trials and Biostatistics, Department of Quantitative Health Sciences, Mayo Clinic, 200 First Street, SW Rochester, MN, 55905, USA. Indicates equal contribution as senior author (Victor M. Montori, Jennifer L. Ridgeway).

## Abstract

**BACKGROUND:** Clinicians often underuse cardiovascular (CV) preventive medications in patients at highest CV risk while overusing them in lower-risk patients (risk-treatment paradox). This study aimed to determine whether implementation strategies promoting shared decision-making (SDM) improved population-level CV preventive care quality and reduced risk-treatment discordance above and beyond integration of an electronic health record (EHR)-embedded SDM tool.

**METHODS:** This was a stepped-wedge, cluster-randomized, implementation-effectiveness trial in primary preventive care practices at three US healthcare systems, conducted between September 2021 and December 2024, enrolling patients aged 40 to 75 years without prior atherothrombotic CV events. System-level analyses included 78,637 patients (235,614 encounters); patient-level analyses included evaluable encounters across usual care [i.e., SDM tool embedded in the electronic health record (EHR)], active implementation (i.e., implementation strategies deployed to support SDM and tool use), and maintenance implementation phases (i.e., step-down implementation support). System-level outcomes were analyzed as the adjusted probability of current use of at least one CV preventive medication in the usual care versus active implementation phases. Patient-level outcomes were analyzed as the interaction between atherosclerotic cardiovascular disease (ASCVD) risk category and SDM tool use on medication use, indicating risk-treatment concordance.

**RESULTS:** The estimated probability of current preventive medication use was 60.9% (95% CI, 60.0%-61.8%) in usual care versus 63.8% (95% CI, 63.0%-64.6%) during active implementation (P<0.001), concentrated in two healthcare systems (interaction P<0.001). No interaction was found between ASCVD risk category and SDM tool use for current, new, or statin medication use (all interaction P>0.05); medication use rose consistently with ASCVD risk across all phases.

**CONCLUSIONS:** Active implementation strategies to support adoption of SDM were associated with modest increases in preventive medication use, but the risk-treatment paradox was not detected at any phase, leaving the contribution of implementation strategies above and beyond EHR integration of SDM tools uncertain.

**Trial Registration:** ClinicalTrials.gov Identifier: NCT04450914. https://clinicaltrials.gov/study/NCT04450914

**WHAT IS KNOWN:**

1. Clinicians often underuse cardiovascular (CV) preventive medications in patients at highest CV risk while overusing them in lower-risk patients (risk-treatment paradox), and shared decision-making (SDM) has been proposed to align treatment intensity with both patient risk and patient references.
2. Encounter tools such as Statin Choice have been found to support SDM in small trials and observational studies, but whether implementation strategies that promote SDM tool use improve population-level preventive care or reduce risk-treatment discordance has not been established.

**WHAT THE STUDY ADDS:**

1. In this stepped-wedge, cluster-randomized trial across three US healthcare systems, active implementation strategies to support SDM were associated with a modest increase in current preventive medication use (60.9% to 63.8%), concentrated in two healthcare systems.
2. Medication rose consistently with atherosclerotic CV disease risk in every study phase, and use of the SDM tool did not change this relationship, so no risk-treatment paradox was detected at any phase.
3. Because the SDM tool was already embedded in the electronic health record (EHR) during usual care, the contribution of implementation strategies above and beyond EHR integration remains uncertain, and tool use was concentrated among a small proportion of clinicians.

## INTRODUCTION

Patients at risk of cardiovascular (CV) disease often manage multiple health conditions and their associated clinical and self-care tasks. Given the potential for excessive treatment burden, which is associated with lower medication adherence and self-management confidence,^1–3^ preventive CV decisions should be sensitive to the magnitude of the threat to each person; the higher the risk of adverse health outcomes, the more justifiable it is to implement a more intense or burdensome CV preventive intervention.

Early in the history of individual medical interventions, such as statins, to prevent CV events, however, investigators identified a paradox: compared to people at high estimated CV risk, clinicians were more likely to prescribe preventive interventions to those at lower risk.^1–3^ This paradox was addressed in part by guidelines that shifted the selection of people for intervention from eligibility based on levels of CV risk factors (e.g., cholesterol or blood pressure) to eligibility based on levels of estimated CV risk; this shift addressed underuse of statins, for example, in people at high CV risk but with low LDL-cholesterol levels (the target for statin use).^4^ High-risk patients tend to have other chronic conditions.^5^ These individuals not only experience polypharmacy and poorly coordinated medical care, but they may also have myriad priorities that displace preventive care. Thus, those who are sicker, and for whom CV events are a greater threat, may end up with less intense preventive interventions, once again exhibiting a risk-treatment paradox. Shared decision-making (SDM) may help address this risk-treatment paradox by enabling patients and clinicians to consider the intensity of preventive interventions in relation to the magnitude of the patient’s CV risk, while accounting for the patient’s preferences, priorities, and circumstances. In this way, SDM may promote preventive care that is concordant with both the patient’s CV risk and what matters to the patient.

We conducted a stepped-wedge implementation-effectiveness study of SDM where the primary aim (implementation) was to identify implementation strategies that foster routine SDM about CV prevention in primary preventive care settings.^6^ Usual care was marked by embedding a conversation tool *(CV Prevention Choice)* that calculates and displays a tailored estimate of CV risk for use by patients and clinicians during their clinical encounter in the EHR.^7^ Active implementation included deployment of strategies aimed at promoting the adoption of *CV Prevention Choice* in clinical encounters with patients for whom SDM is recommended by the American College of Cardiology/American Heart Association (ACC/AHA). These strategies included educational outreach, reminders, at-the-elbow demonstrations; and the identification of clinical champions.^8,9^

The secondary aim (effectiveness), reported here, was to determine whether implementing SDM in routine practice reduced the incidence of the risk-treatment paradox in an at-risk population. In this paper, we report the answers to two questions: (a) Does implementing SDM in participating healthcare systems improve the quality of CV preventive care at the system level; and (b) Does the use of *CV Prevention Choice* improve risk-treatment concordance in at-risk individuals.

## METHODS

### Intervention

The ACC/AHA recommends SDM as an evidence-based practice for CV risk prevention in patients aged 40 to 75 years who have not experienced a first atherothrombotic clinical event.^10^ The SDM tool employed in this trial—*CV Prevention Choice*^7^—is based on the *Statin Choice* SDM tool, which was created in 2005 and has been evaluated in four randomized trials.^11–14^ *CV Prevention Choice* extends the *Statin Choice* tool by including medication classes other than statins (e.g., GLP-1 receptor agonists, bempedoic acid) and lifestyle changes (i.e., diet, exercise, smoking cessation) as ways to lower CV risk.^7^ The tool enables patients and clinicians to review the cumulative effect on the patient’s CV risk of the options selected, as well as their effects on daily routines, cost, and potential adverse effects. Thus, *CV Prevention Choice* can support SDM conversations and the joint development of a treatment plan that, as judged jointly by patients and clinicians, has potential harms, burdens, and costs commensurate with the magnitude of the CV risk the patient faces and the risk reduction the plan affords.

While *CV Prevention Choice* is a web application that can be accessed through an internet browser with data for each patient entered manually, in this study, a link to the tool was embedded in the EHR workflow to encourage adoption. Patient information from the EHR necessary to calculate risk (e.g., age, sex, blood pressure, cholesterol) was transferred through the link to automatically populate the online calculator. The tool also enabled documentation of the conversation, options considered, and decisions made; clinicians could paste this documentation in their notes within the EHR.^15^

### Setting and Design

This stepped-wedge, cluster-randomized, pragmatic trial took place in three U.S. healthcare systems (North Dakota-Minnesota, Georgia, and Virginia) representing three clusters of between 4 and 6 primary care or preventive cardiology practice sites (15 sites total) between September 2021 and December 2024. Eligible patients met the 2019 ACC/AHA guidelines for primary CV prevention (aged 40-75 years and without a prior atherothrombotic clinical event) and had an encounter in a participating site during the study period, while eligible clinicians included all clinicians in those sites who had an encounter with eligible patients during the study period.^6^

There were four study phases. Study start-up (Phase 1) included processes for readying implementation strategies, including preparation of EHRs for integration of *CV Prevention Choice*. Usual care (Phase 2) began when *CV Prevention Choice* was launched in the health system EHR and included passive monitoring of *CV Prevention Choice* utilization. The active implementation stage (Phase 3) included ongoing implementation support to foster increased adoption. The healthcare systems were randomized by the study statistician to determine the order in which they switched from usual care to the active implementation phase, where each healthcare system had a minimum of six months of usual care.^6^ The maintenance implementation phase (Phase 4) followed the completion of the active implementation phase and supported assessment of whether *CV Prevention Choice* utilization persisted after active implementation support ended.

### Data Collection

Each health system sent a monthly dataset of encounters that met eligibility criteria to the coordinating center.^15^ Encounters were identified by site, a de-identified clinician ID, and a unique, random patient identifier by the health system to identify all encounters for that patient within the health system. Also included was an indication of whether *CV Prevention Choice* was accessed during the encounter.

Patient characteristics included visit date, patient age, gender, race, ethnicity, insurance status, and smoking status, as previously described.^15^ When available, patient characteristics also included cholesterol (total and HDL), systolic blood pressure, coronary calcium score, and ICD-10 codes from the past 12 months or participation in a disease registry indicating diagnoses of hypertension and diabetes. Encounter characteristics included visit type (in-person, video, or phone), reason for the visit (unstructured text), and the top two diagnostic codes associated with the visit. Atherosclerotic cardiovascular disease (ASCVD) risk was calculated for all encounters with sufficient data to meet the requirements of the formula,^16^ resulting in both a risk estimate and a corresponding risk category: <7.5%, 7.5 to <20%, 20% to <30%, ≥30%. For encounters in which race was missing, ASCVD risk was calculated using the sex-specific non-Hispanic White (White/Other) pooled cohort equation.

Each system also reported the use of medications of interest (statins, ezetimibe, PCSK-9 inhibitors, incretin-based therapies, SGLT-2 inhibitors, and antihypertensive medications). Two health systems provided the last medication fill date within each class. The third health system identified prescription orders and reported the most recent order date and the last date of medication reconciliation, if reconciliation had occurred since the medication had been ordered. Medication use within each class was categorized as new, current, or previous. Current CV preventive medication use, the primary outcome of interest, was defined as use within the 365 days before and up to 30 days after the encounter. Previous medication use was defined as >365 days since the last use. Other outcomes included new use of at least one CV preventive medication, defined as the first mention of a medication, and new or current statin use.

The study statistician reviewed continuous variables and medication use rates in monthly datasets to confirm that values were within expected ranges and collaborated with health systems to correct values outside those ranges. Health systems were also provided with reports on *CV Prevention Choice* use by site and clinician to ensure accurate data capture. The study was approved by the Mayo Clinic Institutional Review Board (20-002772). Informed consent was not required for the EHR data used in analyses presented here. All study procedures were conducted in accordance with applicable institutional guidelines and regulations.

### Data Analysis

All analyses were conducted according to the intention-to-treat principle, such that all eligible, enrolled encounters were analyzed regardless of the level of intervention received. No imputation was performed for missing data; complete-case analysis was used (i.e., patients who could not have had their ASCVD risk calculated were excluded from the analysis) as these data could be missing for non-random reasons (i.e., choice not to collect labs) (Figure 1). Reporting adheres to the CONSORT extension for stepped-wedge cluster randomized trials.^17^ Descriptive statistics for health system patient populations were summarized using means and standard deviations for continuous variables and counts and percentages for categorical variables. To inform future trial design, we estimated the intraclass correlation coefficient (ICC) at the system level using a null generalized linear mixed model with random intercepts at the system level, as applicable.

**Figure 1:**
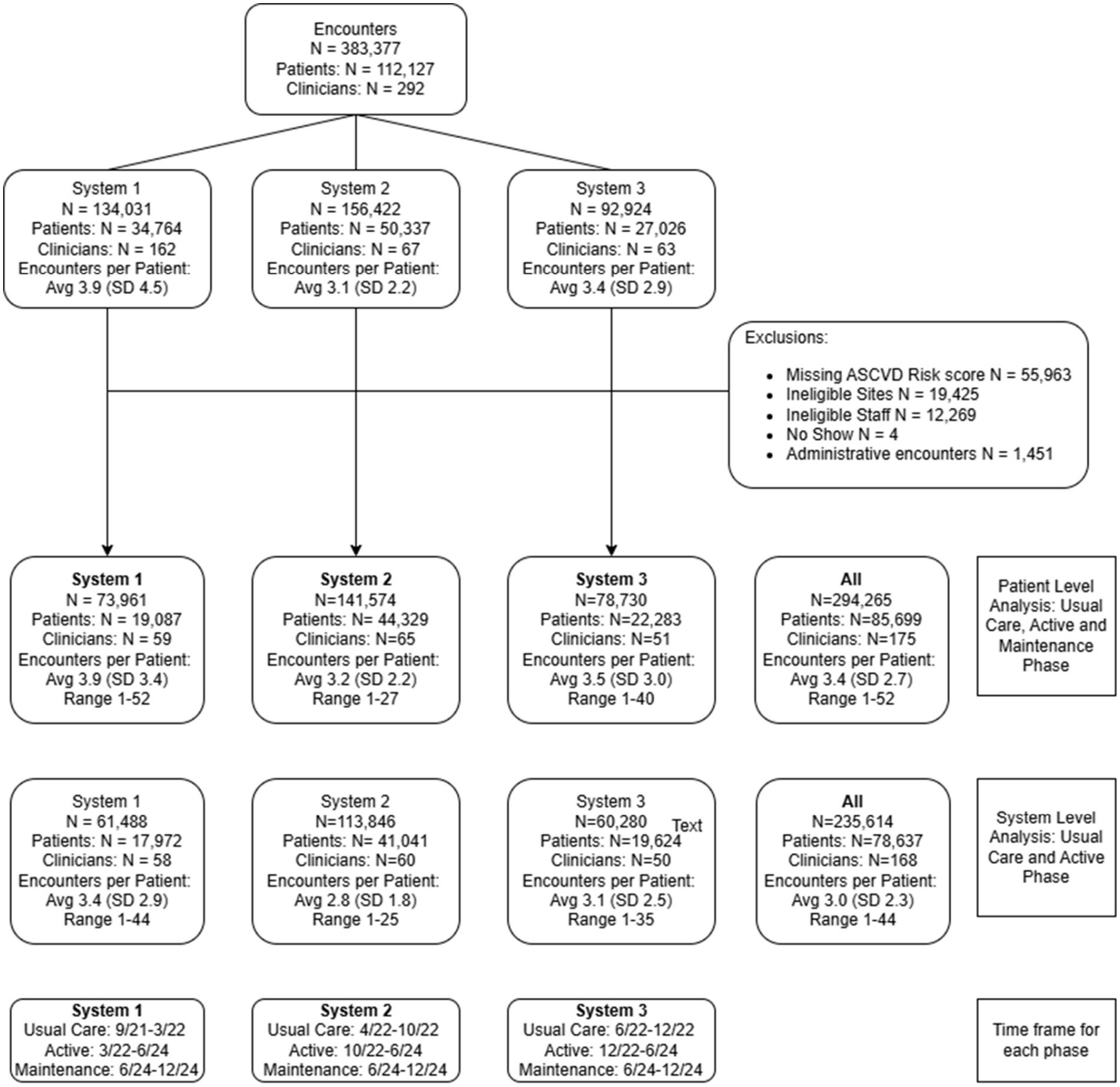
CONSORT Flow Diagram.

#### Implementing SDM in participating healthcare systems improved the quality of CV preventive care at the system level

To determine the extent to which implementing SDM in participating healthcare systems improved the quality of CV preventive care at the system level, we used general estimating equations (GEE) with a binomial distribution and logit link to account for clustering of repeated measures within patients. The model considered the active implementation phase, which included use of implementation strategies, and the preceding usual care phase. The maintenance phase was excluded because this analysis did not aim to assess whether improvement persisted after active implementation support ended.

The model was adjusted for phase (usual care versus active implementation), ASCVD risk as a continuous variable with a log transformation to account for its lack of a normal distribution (which efficiently controls for patient factors such as age, sex, multimorbidity, and risk factors), *CV Prevention Choice* use, and site and health system as fixed effects. Estimated marginal means (least squares means) for the passive and active implementation phase were calculated to obtain model-adjusted proportions of patients with at least one current CV preventive medication, along with 95% confidence intervals (back-transformed to the probability scale using the inverse logit function). The interaction effect between intervention timing and health system was assessed using a Wald chi-square test statistic, with p<0.05 considered significant.

#### Use of CV Prevention Choice improved risk-treatment concordance in at-risk individuals

To estimate the extent to which use of *CV Prevention Choice* improves risk-treatment concordance among at-risk individuals, we identified whether recommended CV prevention medication classes were currently in the patient’s treatment regimen and whether new ones were started, as well as the presence of new or current statin use. All evaluable patients in each phase of the study (usual care, active implementation, and maintenance) were included.

Medication counts overall and within each type were assessed descriptively according to the timing of the phase of study. All analyses used GEE models with a binomial distribution and logit link to account for clustering of repeated measures within patients. The model adjusted for study phase (usual care versus active implementation versus maintenance), *CV Prevention Choice* tool use, ASCVD risk category, and health system. When modeling for new medications, the models were also adjusted for the count of current medications (0, 1, versus 2+). The key aim of these models was to assess the extent to which the intensity of prevention correlated with the magnitude of patient ASCVD risk and whether risk concordance improved or changed by study phase. Interaction terms were assessed for each model, with the interaction between *CV Prevention Choice* tool use and ASCVD risk category using a Wald chi-square test. Overall estimates of *CV Prevention Choice* use and non-use were reported when the interaction was not significant. Additional models were fit separately within the risk categories of interest to evaluate associations within each subgroup. Estimated marginal means (least squares means) for each implementation phase (usual care, active implementation, and maintenance) were calculated to obtain model-adjusted proportions of patients with at least one current CV preventive medication, along with 95% confidence intervals (back-transformed to the probability scale using the inverse logit function).

In secondary analyses, interaction terms were added to GEE models to examine several types of heterogeneity of treatment effect due to possible changes or improvements in effectiveness (interaction of intervention with time). These analyses included assessing tool use over time (from usual care to the start of maintenance) and exploring whether effects varied with changes in tool use over time. Although we did not hypothesize differences by sex or race, we tested for interactions with patient sex and minority race status.

The study statistician (MEB) and the study principal investigators (VMM, JLR) had full access to all the data in the study and take responsibility for the integrity of the data and the accuracy of the data analysis. The data underlying this study are publicly available at Harvard Dataverse (https://dataverse.harvard.edu/dataverse/SDM4IP).

## RESULTS

**Table 1** describes patient encounter characteristics across healthcare system cohorts and system-level ICCs for key variables. Clinician actions accounted for 68% of the variation in *CV Prevention Choice* use. Most encounters involved women (58%), and the average patient age was 58 years. Health system 3 had a lower CV risk profile than health systems 1 and 2, including lower mean ASCVD risk (8% versus 10% and 10%), a higher proportion of patients with ASCVD risk <7.5% (62% versus 51% and 52%), and a lower proportion with diabetes (15% versus 28% and 25%). Additional demographic characteristics are shown in Supplemental Table S1.

**Table 1.** Encounter demographics by health system.

|  | **Health System** |  |  |  |
|  | **Health System 1 (N=73961)** | **Health System 2 (N=141574)** | **Health System 3 (N=78730)** | **ICC - System** |
|---|---|---|---|---|
| **Age (years):** Mean (SD) | 59 (10) | 59 (10) | 57 (11) |  |
| <65 | 48861 (66.1%) | 94867 (67.0%) | 54912 (69.7%) | 0.002 |
| >=65 | 25100 (33.9%) | 46707 (33.0%) | 23818 (30.3%) |  |
| **Patient Gender** |  |  |  | 0.001 |
| Female | 42798 (57.9%) | 84160 (59.4%) | 43826 (55.7%) |  |
| Male | 31163 (42.1%) | 57414 (40.6%) | 34904 (44.3%) |  |
| **ASCVD Risk:** Mean (SD) | 10 (9) | 10 (10) | 8 (9) | 0.02 |
| <7.5 | 37461 (50.6%) | 73939 (52.2%) | 49036 (62.3%) | 0.013 |
| 7.5-19.9 | 25975 (35.1%) | 46286 (32.7%) | 21463 (27.3%) | 0.007 |
| 20-29.9 | 7037 (9.5%) | 13429 (9.5%) | 5463 (6.9%) | 0.008 |
| 30+ | 3488 (4.7%) | 7920 (5.6%) | 2768 (3.5%) | 0.012 |
| **CV Prevention Choice Used** | 930 (1.3%) | 1335 (0.9%) | 833 (1.1%) | 0.004 |
| **Diabetes** | 20769 (28.1%) | 35853 (25.3%) | 11401 (14.5%) | 0.04 |
| **Hypertension** | 40648 (55.0%) | 88649 (62.6%) | 40513 (51.5%) | 0.011 |
| **HDL** |  |  |  |  |
| Ideal:>=60 | 19622 (26.5%) | 49288 (34.8%) | 34359 (43.6%) | 0.03 |
| Borderline: Women 40-59, Men 50-59 | 27588 (37.3%) | 51038 (36.1%) | 23843 (30.3%) | 0.006 |
| Too Low: Women <40, Men <50 | 26751 (36.2%) | 41248 (29.1%) | 20528 (26.1%) | 0.012 |
| **Blood Pressure** |  |  |  |  |
| Normal:<120 | 21170 (28.6%) | 37349 (26.4%) | 32195 (40.9%) | 0.024 |
| Prehypertension:120-139 | 45168 (61.1%) | 68513 (48.4%) | 35824 (45.5%) | 0.022 |
| Hypertension stage 1: 140-159 | 6271 (8.5%) | 28307 (20.0%) | 8850 (11.2%) | 0.05 |
| Hypertension stage 2: >=160 | 1352 (1.8%) | 7405 (5.2%) | 1861 (2.4%) | 0.061 |
| **Total Cholesterol** |  |  |  |  |
| Desirable:<200 mg/dL | 47536 (64.3%) | 94036 (66.4%) | 48477 (61.6%) | 0.002 |
| Borderline:200-239 mg/dL | 18882 (25.5%) | 34619 (24.5%) | 21449 (27.2%) | 0.001 |
| High:>=240 mg/dL | 7543 (10.2%) | 12919 (9.1%) | 8804 (11.2%) | 0.003 |
| **LDL** |  |  |  |  |
| Optimal:<100 mg/dL | 16255 (44.0%) | 37719 (40.1%) | 35645 (45.3%) | 0.002 |
| Near optimal:100-129 mg/dL | 11456 (31.0%) | 31255 (33.2%) | 23081 (29.4%) | 0.002 |
| Borderline:130-159 mg/dL | 6361 (17.2%) | 17358 (18.5%) | 13959 (17.8%) | 0.0 |
| High:160-189 mg/dL | 2224 (6.0%) | 5928 (6.3%) | 4815 (6.1%) | 0.0 |
| Very high:>190 mg/dL | 638 (1.7%) | 1767 (1.9%) | 1133 (1.4%) | 0.004 |
| Missing | 37027 | 47547 | 97 |  |
| **Patient Race** |  |  |  |  |
| White | 68027 (92.8%) | 93214 (66.5%) | 49504 (73.3%) | 0.17 |
| Black | 1091 (1.5%) | 33762 (24.1%) | 8846 (13.1%) | 0.34 |
| AI/AN | 2731 (3.7%) | 219 (0.2%) | 117 (0.2%) | 0.40 |
| Asian | 940 (1.3%) | 3778 (2.7%) | 3687 (5.5%) | 0.10 |
| PI/NH | 39 (0.1%) | 84 (0.1%) | 67 (0.1%) | 0.02 |
| Other | 422 (0.6%) | 7306 (5.2%) | 4031 (6.0%) | 0.27 |
| More than one | 61 (0.1%) | 1844 (1.3%) | 1326 (2.0%) | 0.38 |
| Missing | 650 | 1367 | 11152 |  |
| **Patient Ethnicity** |  |  |  |  |
| Hispanic | 1308 (1.8%) | 6262 (4.5%) | 5690 (9.9%) | 0.14 |
| Not Hispanic | 72008 (98.2%) | 133015 (95.5%) | 51808 (90.1%) |  |
| Missing | 645 | 2297 | 21232 |  |
| **Visit Type** |  |  |  |  |
| Office Visit | 73602 (99.5%) | 131091 (92.6%) | 67840 (86.2%) | 0.41 |
| Telemedicine | 245 (0.3%) | 10483 (7.4%) | 10890 (13.8%) | 0.46 |
| Telephone | 114 (0.2%) | 0 (0.0%) | 0 (0.0%) | 0.97 |

### Implementation of SDM in participating healthcare systems improved the quality of CV preventive care at the system level

A total of 78,637 patients contributed 235,614 evaluable encounters during the usual care and active implementation phases. Patients had an average of three evaluable encounters (median of 2, IQR 1 to 4; **Figure 1**). The average estimated probability of receiving any CV preventive medication increased from 60.9% (95% CI 60.0, 61.8) during usual care phase to 63.8% (95% CI 63.0, 64.6) during active implementation (*p*<0.0001) (**Table 2**). This probability differed significantly across health systems (Wald χ²=96.71, df=2; P<0.0001). The largest increase occurred in health system 2, where the probability rose by 5.9 percentage points, from 52.2% (95% CI, 51.1%–53.2%) to 58.1% (95% CI, 57.2%–59.0%). The probability increased from 63.2% to 64.6% in health system 1 and from 66.9% to 68.5% in health system 3, but the confidence intervals overlapped.

**Table 2.**
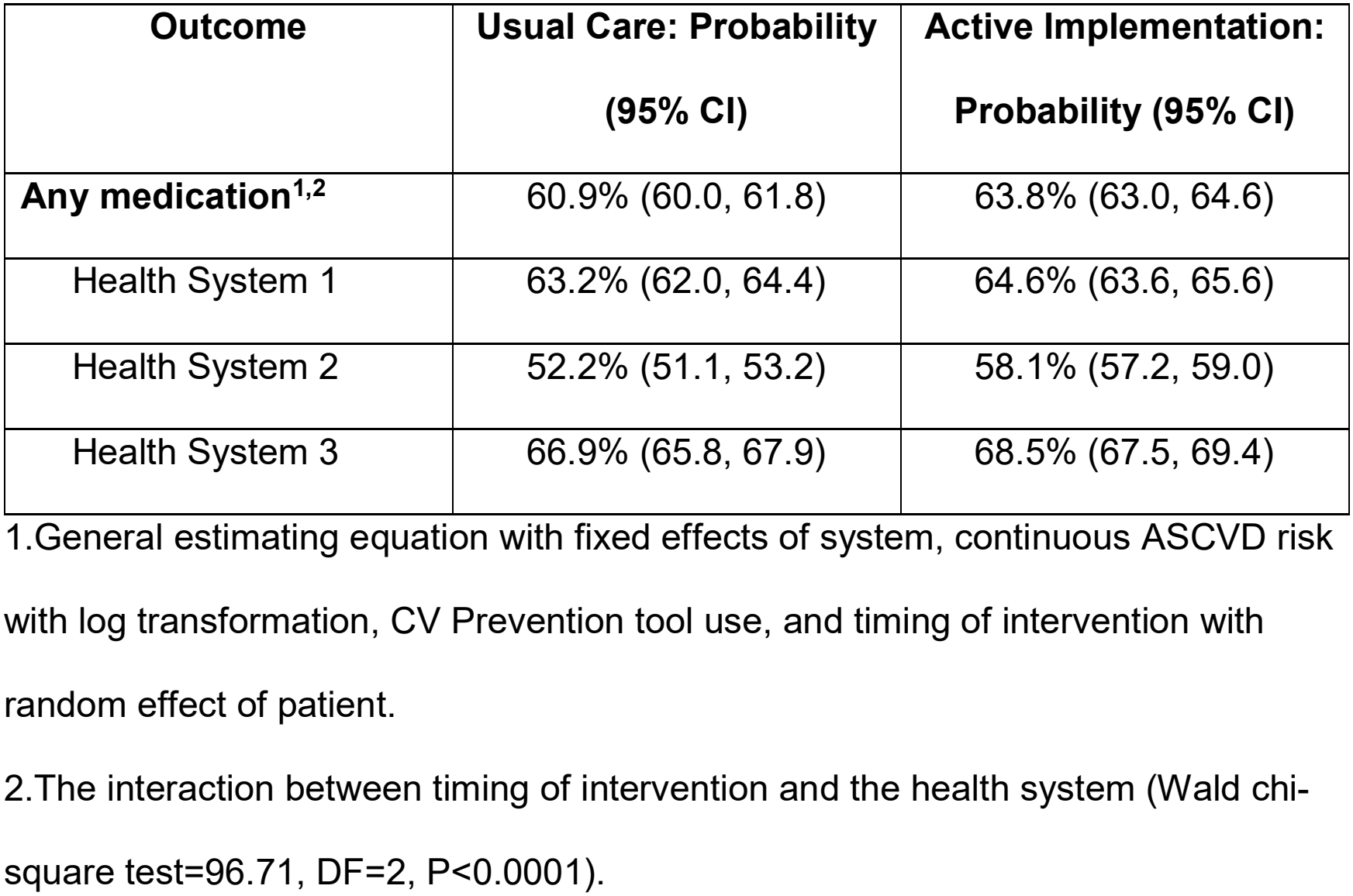
Quality of CV Preventive Care.

### Use of CV Prevention Choice improved risk-treatment concordance in at-risk individuals

A total of 294,265 evaluable encounters with 85,699 patients contributed during all three phases of usual care, active implementation, and maintenance. Supplementary Table S2 shows medication counts by study phase. For the patient-level analysis of risk-concordant care, the adjusted probability of medication use increased, as expected, across increasing ASCVD risk categories, although confidence intervals were especially large for higher-risk categories. There was no evidence that the association between ASCVD risk and medication use differed with versus without *CV Prevention Choice* use for any CV preventive medication (Wald χ²=1.0, df=2; P=0.79), new medication (Wald χ²=4.4, df=2; P=0.22), or statin (Wald χ²=4.0, df=2; P=0.26), as shown in Figure 2 and Supplementary Table S3.

**Figure 2:**
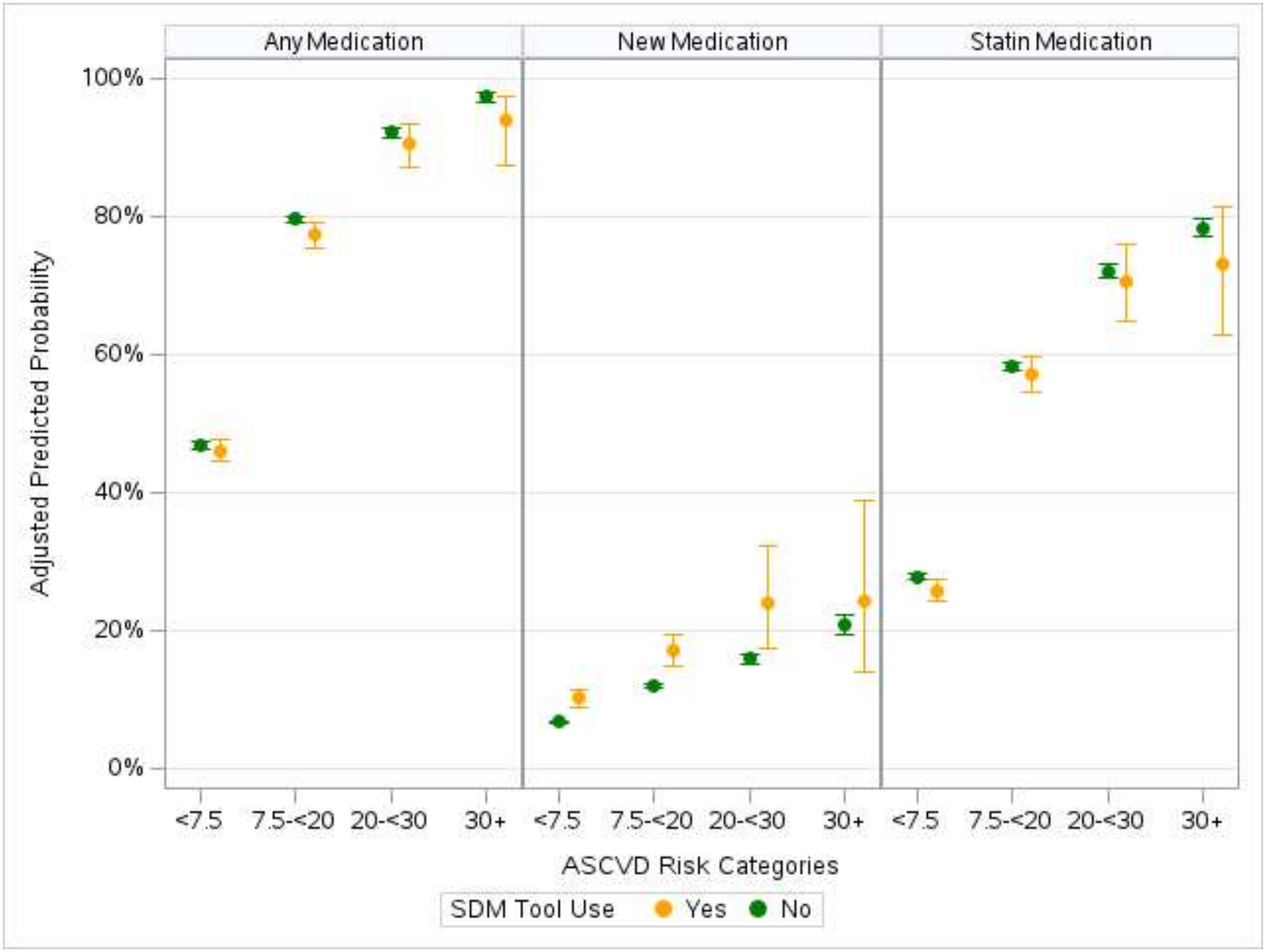
**Concordance in the use of CV preventive medications by ASCVD risk categories and the use of CV Prevention Choice** Footnote: Models were fit with generalized estimating equations (binomial distribution, logit link), accounting for clustering of repeated measures within patients. Models were adjusted for study phase (usual care versus active implementation), CV Prevention Choice tool use, atherosclerotic cardiovascular disease risk category, and health system. Models of new medications were additionally adjusted for the count of current medications (0, 1, or 2+).

Heterogeneity-of-treatment-effect analyses found significant differences by gender (Wald χ²=13.25, df=2; P=0.001) and race (Wald χ²=13.90, df=2; P=0.001; Supplementary Table S4). The adjusted probability of medication use among female patients increased from 62.9% (95% CI, 62.0%–63.8%) during usual care to 66.0% (95% CI, 65.2%–66.8%) during active implementation and 69.4% (95% CI, 68.6%– 70.1%) during the maintenance phase, an absolute increase of 6.5 percentage points. Among male patients, the probability increased from 55.3% (95% CI, 54.3%– 56.2%) to 58.7% (95% CI, 57.9%–59.5%) and 63.7% (95% CI, 62.8%–64.6%), an absolute increase of 8.4 percentage points.

Using least-squares means from the model with significant interaction, medication use among patients categorized as minority race increased from 62.6% (95% CI, 61.5%–63.8%) to 66.8% (95% CI, 65.9%–67.8%) and then to 71.4% (95% CI, 70.4%–72.4%), representing an absolute increase of 8.8 percentage points.

Among patients categorized as not minority race, medication use increased from 59.3% (95% CI, 58.5%–60.2%) to 62.4% (95% CI, 61.7%–63.2%) and then to 66.3% (95% CI, 65.6%–67.1%), representing an absolute increase of 7.0 percentage points (Supplementary Table S5).

## DISCUSSION

Here we report the effect that implementation strategies promoting SDM and use of an EHR-embedded SDM tool had on CV risk-concordant care in three geographically diverse healthcare systems. At the health system level, the adjusted probability of receiving any CV preventive medication increased by 2.9 percentage points from usual care to active implementation. This change varied across health systems, with the largest increase (52.2% to 58.1%) occurring in the system with the lowest baseline rate. Because usual care included EHR integration of the tool, these findings suggest an association between active implementation and medication use, although the contribution of implementation strategies beyond EHR integration alone remains uncertain. The majority of variation in the use of *CV Prevention Choice* (67.7%) was clinician-driven. Coupled with our previous work showing that clinician superusers potentially drove change in some sites^8,9^, this may provide further evidence that implementation strategies were effective at the clinician level, even when they did not generate large changes at the health system level.

At the patient population level, medication use increased with risk, but there was no discernable risk-treatment paradox, and *CV Prevention Choice* use did not modify the association between risk and medication use. Medication use increased significantly across phases by gender and race, but CV Prevention Choice use remained unchanged.

### Comparison with other research

Previous reports have assessed the effect of interventions, often targeting guideline adherence, to correct the underuse of evidence-based interventions in patients at high risk for CV events without concomitant efforts to reduce the use of these interventions in low-risk groups. These strategies have sought to educate clinicians, estimate and display personalized estimates of CV risk within clinical or electronic workflows, and provide decision support, mostly targeting clinicians.^18^ In these contexts, SDM is often considered an intervention that may improve patient adherence to prescribed interventions. Encounter tools such as *CV Prevention Choice* are designed to support both patients and clinicians in collaborative deliberation. In this sense, it is worth citing the first randomized trial evaluating the efficacy of the *Statin Choice* tool (also an encounter tool) versus usual care in patients living with type 2 diabetes. This small trial found that almost all statin initiations in high-risk patients and one of three statin starts in lower-risk patients occurred in the SDM arm.^14^ In the delivery of preventive services in primary care, Solberg et al. found that support and assistance for engaged teams improved preventive care processes; however, there was insufficient evidence to determine whether these improvements corresponded to greater adoption.^19^ This is similar to our finding that adoption occurred among engaged clinicians but did not necessarily correspond to the adoption of risk-concordant treatments.

This trial has limitations. Key among them is the inability to track the recommendation and uptake of nonpharmacological CV preventive interventions (e.g., Mediterranean diet, 150 minutes of exercise per week, smoking cessation), limiting our assessment of risk concordance to medication use, even though low-risk patients, in particular, may benefit from lifestyle modifications. Furthermore, *CV*

*Prevention Choice* was available to all clinicians accessing the EHR during the study period, and there was no mechanism within the EHR to indicate use of SDM with *CV Prevention Choice*. This resulted in a large number of encounters that may have been inappropriate for CV risk discussion, thereby reducing our ability to detect a signal if one existed.

Strengths include the stepped-wedge design, which helped account for time trends while enabling us to offer all participating clinics the opportunity to use the intervention. The clustered design also enabled us to account for site-level norms, the incorporation of innovations, and preferences for patient-centered care.

### Implications for research, practice, and policy

The approach chosen to address the risk-treatment paradox, SDM, has a central limitation: relying on an encounter tool or any encounter-based intervention to ensure individualization of CV prevention fails to reach undertreated, high-risk patients who do not or cannot participate in primary or preventive cardiology care.

On the other hand, patients attracted to consumer-oriented preventive programs, particularly those at low risk but with higher CV risk factor values (e.g., middle-aged premenopausal women with high HDL cholesterol levels (protective) who present with high total and LDL cholesterol levels as their only CV risk factor), may be more likely to overuse pharmacological CV preventive interventions despite their low risk. Their preferences for such interventions may not change after using an SDM tool such as *CV Prevention Choice*.

A further challenge, observed in the practice patterns of some clinics and clinicians, was the practice of obtaining laboratory tests after the visit.^8^ This meant that risk calculations were conducted using outdated data or could not be generated, leaving the SDM tool unused. *CV Prevention Choice* was developed for use by a clinician and patient during an encounter and, therefore, would not be useful during telephone follow-up calls to review the test results, which are often conducted by a non-prescribing member of the team.

As previously reported, CV Prevention Choice use increased from 0.8% of encounters in usual care to 4.9% during active implementation and 8% in the maintenance phase, but adoption was concentrated among a relatively small proportion of clinicians (43% of clinicians were classified as adopters).^8^ Integration of *Statin Choice* into the EHR, which we describe as the usual care phase in this trial, similarly resulted in substantial use over time in another large health system.^20^ In another observational study, clinicians caring for about 17,000 patients used *Statin Choice* without any intervention to promote its use in about 13% of patients (average 10-year ASCVD risk, 10%). Clinicians were more likely to use the SDM tool in patients at higher ASCVD risk and less likely to use it in women and Black patients. The strongest predictor of a statin prescription in this population was use of *Statin Choice* (27% received a prescription after using the tool versus 5% among those who did not), suggesting a large effect and raising the possibility that the tool may have been used to justify a recommendation or persuade patients rather than to support collaborative deliberation.^21^

Taken together, our results suggest that healthcare systems cannot confidently rely on the use of an encounter tool, such as *CV Prevention Choice* or its precursor, *Statin Choice*, to promote SDM as a method for optimizing patient-centered, risk-concordant use of CV preventive interventions. Despite the infrequent use of the SDM tool, we observed an increase in the prevalence of CV preventive medication use and in the initiation of preventive medications during the active implementation phase. This suggests that the implementation strategies may have driven this change in medication use, perhaps by increasing awareness of and attention to CV prevention. Conversely, there was no significant change in the distribution of CV prevention medications across risk groups, with evidence at all time points inconsistent with the existence of an important risk-treatment paradox at any of the participating healthcare systems.

SDM is often recommended by clinical practice guidelines as a patient-centered method of guideline implementation. Future research should explore for which patients and during which encounters clinicians should use tools like *CV Prevention Choice* and clarify for what purpose, e.g., to support adherence to recommended care or to identify people whose biomedical, personal, or socioeconomic circumstances, preferences, goals, or priorities call for deviating from recommended care. In these instances, SDM tools should be carefully embedded in clinical and informatics workflows and deployed alongside other effective guideline adherence interventions (e.g., audit and feedback, academic detailing, favorable clinical and informational workflows).

## CONCLUSION

The active implementation of an SDM tool embedded in the EHR for use during routine clinical encounters at three diverse healthcare systems increased the initiation and use of CV preventive medications among at-risk patients, irrespective of estimated CV risk. The intervention was designed to prevent the risk-treatment paradox in the primary prevention of CV events. At baseline and at the end of follow-up, patients at the highest risk received the most intensive preventive interventions, irrespective of exposure to the implementation strategies or use of the SDM tool.

## Data Availability

The study statistician (MEB) and the study principal investigators (VMM, JLR) had full access to all the data in the study and take responsibility for the integrity of the data and the accuracy of the data analysis. The data underlying this study are publicly available at Harvard Dataverse.

https://dataverse.harvard.edu/dataverse/SDM4IP

## ACKNOWLEDGMENTS

The authors would like to thank the staff of the Mayo Clinic Care Network, as well as the administrative, clinical, and research partners in the participating healthcare systems. They would also like to acknowledge support from the Robert D. and Patricia E. Kern Center for the Science of Health Care Delivery.

## Author Contributions

JLR, VMM, and MEB conceived of the study design and wrote the original protocol. JLR, MEB, VN, YLG, CSK, VM, RJT, and VMM led the investigation. VM, KL, and DLG participated in data curation, and HJ, VN, AD, YLG, CSK, and KL led project administration. MEB conducted formal analyses, and MEB prepared the initial draft of this manuscript. MEB, JLR, MAA, and VMM provided critical edits and revisions. All authors read and approved of the final manuscript.

## Supplemental Material

Tables S1–S5

## Nonstandard Abbreviations and Acronyms

ACC/AHA: American College of Cardiology/American Heart Association
ASCVD: atherosclerotic cardiovascular disease
CV: cardiovascular
EHR: electronic health record
GEE: generalized estimating equations
ICC: intraclass correlation coefficient
SDM: shared decision-making

